# Intravenous acetaminophen and postoperative delirium after elective spine surgery in older adults: A real-world data analysis

**DOI:** 10.64898/2026.12.30.26367666

**Authors:** Naoki Segi, Hiroaki Nakashima, Takahiro Imaizumi, Sadayuki Ito, Jun Ouchida, Yasuhiro Nagatani, Yuya Okada, Yosuke Takeichi, Yujiro Kagami, Hiroto Tachi, Kazuma Ohshima, Keisuke Ogura, Shiro Imagama

## Abstract

**Study design:** Retrospective cohort study.

**Background:** Postoperative delirium is a common and costly complication of spine surgery in older adults. Although evidence suggests that scheduled intravenous acetaminophen may reduce postoperative delirium, it is unclear whether its routine use prevents delirium after spine surgery.

**Methods:** In this retrospective cohort study using a Japanese multicenter administrative database, we identified admissions of patients aged ≥65 years undergoing elective spine surgery for degenerative disease (November 2013–December 2023). The exposure was intravenous acetaminophen on the day of surgery (postoperative day [POD] 0). The outcome was pharmacologically managed delirium, defined as new use of haloperidol injection, quetiapine, or olanzapine on POD 1–7. We used multivariable logistic regression, propensity score matching, and inverse probability weighting. Single-day and continued use were compared in an exploratory landmark analysis at POD 1.

**Results:** Of 153,371 admissions, 97,449 (63.5%) received intravenous acetaminophen on POD 0; use rose from 14% in 2014 to 80% in 2023. The outcome occurred in 1.8% and 1.5% of admissions with and without intravenous acetaminophen (adjusted odds ratio [OR] 1.00; 95% confidence interval [CI] 0.85–1.17). Matching (0.95; 0.84–1.08), weighting (0.96; 0.80–1.16), and adjustment for perioperative factors (0.96; 0.83–1.10) gave consistent results. In the exploratory analysis, continuation on POD 1 was associated with higher odds than single-day use (OR 1.33; 1.06–1.65), but this association was attenuated after adjustment for perioperative factors and opioid dose (1.20; 0.97–1.48).

**Conclusions:** In older adults undergoing elective spine surgery, routine intravenous acetaminophen on the day of surgery was not associated with reduced pharmacologically managed delirium. Trials of scheduled regimens with direct delirium assessment are needed.

## Introduction

Postoperative delirium is an acute disturbance of attention and cognition that is among the most common complications of surgery in older adults.^1,2^ It is associated with longer hospital stay, institutional discharge, persistent cognitive decline, death, and substantial health care costs.^1–3^ In a prospective cohort of older adults undergoing spine surgery, 40.5% developed delirium, nearly half of which was purely hypoactive, and delirium was independently associated with longer stay, higher charges, and lower odds of discharge to home.^4^ Studies using administrative data report much lower rates, because only clinically recognized cases are recorded, but similar associations with outcomes and costs.^5,6^ Because many of its risk factors are patient- and surgery-related and cannot be modified,^7^ reducing postoperative delirium after spine surgery requires interventions that can be applied in routine perioperative care.

Prevention targets precipitating factors such as pain, opioids and other deliriogenic medications, inflammation, and sleep disruption.^2,8,9^ Multicomponent nonpharmacological interventions reduce delirium incidence^10^, and among pharmacological approaches, dexmedetomidine has the most consistent evidence in older patients undergoing spine surgery.^11^ Intravenous acetaminophen has attracted attention as an opioid-sparing analgesic that may also act centrally. In the DEXACET randomized trial, scheduled intravenous acetaminophen (1 g every 6 hours for 48 hours) reduced in-hospital delirium after cardiac surgery from 28% to 10% in patients aged ≥60 years, together with less breakthrough opioid use.^12^ The intravenous route achieves higher and earlier cerebrospinal fluid concentrations than the oral route.^13^ Observational studies of older patients with hip fracture have also reported less delirium with intravenous acetaminophen.^14,15^ However, a systematic review concluded that the evidence in hip fracture is very limited and of low quality,^16^ and a randomized trial of scheduled oral acetaminophen in older noncardiac surgical patients admitted to intensive care did not significantly reduce delirium.^17^

Spine surgery in older adults is increasing; in the United States, elective lumbar fusion in patients aged ≥65 years more than doubled between 2004 and 2015,^18^ and in Japan the proportion of very old patients undergoing spinal instrumentation continues to rise.^19,20^ Because intravenous acetaminophen is already widely used for postoperative analgesia and is well tolerated, it would be an attractive preventive strategy. However, its effect on delirium after spine surgery has not been evaluated, and whether routine use, which typically differs from the scheduled DEXACET regimen, confers any benefit is unknown. We therefore used multicenter real-world data to examine the association between intravenous acetaminophen on the day of surgery and pharmacologically managed postoperative delirium in older adults undergoing elective spine surgery. As an exploratory aim, we compared single-day use with continued use on the day after surgery to inform the design of future trials.

## Materials and Methods

### Data source

This retrospective cohort study used the Medical Data Vision Co., Ltd. (MDV) database, which contains health insurance claims and Diagnosis Procedure Combination administrative data from more than 300 Japanese acute care hospitals, representing approximately 20% of all acute care hospitals in Japan.^21^ MDV supplied records for all patients who underwent spinal surgery at participating hospitals between April 2008 and December 2023. These included demographics, diagnoses coded according to the International Classification of Diseases, Tenth Revision (ICD-10), date-stamped procedures and drug administrations, and discharge abstracts (Form 1) recording activities of daily living, dementia status, and admission information; their validity has been reported previously.^22^ A unique anonymized patient identifier allows tracking across institutions, but hospital identifiers were not provided. This study was conducted in accordance with the Declaration of Helsinki, and the Institutional Review Board waived informed consent because only de-identified data were analyzed.

### Study population

The unit of analysis was the hospital admission, with split Form 1 records combined. The initial population comprised 662,523 admissions from November 2013 onward, when intravenous acetaminophen (Acelio^®^, 1,000 mg/100 mL) became available in Japan. We excluded admissions of patients aged <18 years and admissions with a length of stay ≤1 day, delirium (F05) present on admission, schizophrenia-spectrum, mood, or intellectual disorders (F2x, F3x, or F7x), hepatic failure (K72), or an outpatient prescription of any antipsychotic (Anatomical Therapeutic Chemical [ATC] class N05A) within 90 days before admission. We also excluded spinal surgery for tumor, trauma, dislocation, or congenital deformity, and procedures not consistent with elective surgery for degenerative disease, such as percutaneous vertebroplasty and intradiscal condoliase injection (Supplemental Table S1). The first spinal surgery during the admission was defined as the index surgery and its date as postoperative day (POD) 0. We then excluded admissions without spinal surgery, with discharge on POD 0, with patient-owned antipsychotics, or with any outcome drug, other antipsychotic, suvorexant, or ramelteon administered on or before POD 0, so that every outcome event followed the exposure window. The analysis was restricted to patients aged ≥65 years and to complete cases with a classifiable surgical procedure.

### Exposure

The primary exposure was any administration of intravenous acetaminophen on POD 0, including intraoperative and immediate postoperative doses, identified by receipt codes (Supplemental Table S2). The recorded quantity was the number of 1,000 mg vials per day (≤4 in 99.9% of records). To distinguish single-day from continued use, we classified use on POD 0–1 as none, POD 0 only (single-day use), or POD 0 and continued on POD 1. Continued use was further divided into <3 and ≥3 vials on POD 1, with partial vials from weight-based dosing counted as recorded. The DEXACET trial administered 1,000 mg every 6 hours for 48 hours;^12^ because administration times are not recorded, no category is equivalent to this regimen. Exposure was fixed at POD 0, so later initiation, even after an outcome event, did not change it; admissions starting on POD 1 were reported separately.

### Outcomes

The primary outcome was pharmacologically managed postoperative delirium, defined as the first new administration on POD 1–7 of haloperidol injection, quetiapine, or olanzapine, the drugs commonly used to treat delirium in Japanese hospitals. Patient-owned medications were not counted. Antipsychotic-based definitions of delirium in claims data have low sensitivity but high specificity, with better sensitivity for hyperactive and severe delirium.^23^ Secondary outcome definitions were haloperidol injection only; an expanded definition that added risperidone, perospirone, or aripiprazole; and a composite of the primary outcome or a diagnosis of delirium (F05) arising after admission, assessed over the entire admission because onset dates are not recorded for diagnoses. Risperidone was included only in the expanded definition because it is widely prescribed for behavioral and psychological symptoms of dementia, making its new use less specific.

### Covariates

Covariates were selected a priori and measured before or at time zero: age, sex, Barthel index at admission, dementia (any grade on the Japanese dementia independence scale), emergency admission, Charlson comorbidity index calculated from comorbidities present on admission with Quan’s ICD-10 algorithm,^24^ surgical category, preoperative length of stay (0, 1, 2, or ≥3 days), hospital bed size (≤199, 200–499, or ≥500 beds), cancer care hospital designation, calendar year of surgery, and POD 0 administration of non-intravenous acetaminophen and of systemic non-steroidal anti-inflammatory drugs (NSAIDs). Surgical category was defined by the most invasive procedure during the admission as minimally invasive (endoscopic or percutaneous), open decompression (including laminectomy and laminoplasty), short-segment fusion, or long-segment fusion (fusion with a multilevel fusion add-on code, or scoliosis surgery) (Supplemental Table S1). Opioid use, a potential mediator of any opioid-sparing effect, was added only in sensitivity analyses. Opioids are defined in Supplemental Table S2; fentanyl injection, recorded on POD 0 in 91% of admissions mostly as part of general anesthesia, was counted only from POD 1 onward.

For sensitivity analyses, we identified additional perioperative factors strongly associated with delirium: intensive or high care unit stay, transfusion (allogeneic or autologous), and dexmedetomidine on POD 0; benzodiazepines or hypnotics prescribed within 90 days before admission or given before surgery; anesthesia time, estimated from the general anesthesia fee (≤3, >3–4, >4–5, or >5 hours); and surgical site (cervical or thoracolumbar), from the principal diagnosis (drug definitions in Supplemental Table S2). Opioid dose was expressed as morphine milligram equivalents (MME) using standard conversion factors; 3.6% of opioid records could not be converted.

### Statistical analysis

Baseline characteristics were compared using standardized mean differences (SMDs). Because hospital identifiers were unavailable, we constructed a proxy hospital identifier from bed size, cancer care hospital designation, and the start and end months of data provision, which yielded 228 clusters.

The primary analysis used multivariable logistic regression with cluster-robust standard errors at the proxy hospital level. The average treatment effect in the treated (ATT) was also estimated^25^ using 1:1 nearest-neighbor matching with replacement on the logit of the propensity score (caliper, 0.1 standard deviations; standard errors clustered on the patient) and inverse probability of treatment weighting (IPTW) trimmed at the 99th percentile. Covariate balance was considered adequate when the absolute SMD was <0.1.

Sensitivity analyses included the alternative outcome definitions, restriction to patients aged ≥75 years, a 180-day antipsychotic washout, additional adjustment for opioid use or MME on POD 0–2, additional adjustment for the perioperative factors described above (with logistic regression and IPTW), exclusion of patients who received intravenous acetaminophen before surgery, and subgroups by surgical category. Admissions with new outcome drug use on POD 0, excluded because the order of events on the day of surgery cannot be determined, were added back with the outcome extended to POD 0–7. Because a single POD 0 dose of haloperidol injection may be given for postoperative nausea and vomiting or emergence agitation, we also counted POD 0 use as onset only when continued on POD 1–7.

Dose–response was assessed with a landmark design:^25^ among patients still hospitalized and free of the outcome at the end of POD 2, the number of intravenous acetaminophen administrations on POD 0–2 was related to the outcome on POD 3–7. Secondary exposures were acetaminophen by any route on POD 0, the average daily dose by any route on POD 0–2 (<1,000, 1,000–1,999, or ≥2,000 mg/day; landmark design), the route (intravenous, non-intravenous only, or none), and intravenous acetaminophen alone versus NSAIDs alone as an active comparator. To assess confounding by hospital practice, we analyzed tertiles of the leave-one-out hospital-level proportion of POD 0 use (hospitals with ≥20 admissions).

In an exploratory analysis, single-day and continued use were compared with a landmark design at POD 1,^25^ because continuation depends on the early postoperative course. Admissions free of the primary outcome and still hospitalized through POD 1 were followed for the outcome on POD 2–7, with non-intravenous acetaminophen and NSAIDs redefined over POD 0–1. Each pattern was compared with no intravenous acetaminophen, and continued use was also compared with POD 0 only. Among POD 0 users, we further examined the number of vials on POD 1 (0, 1, 2, or ≥3, and per vial). Sensitivity analyses added opioid use on POD 0–1, added the perioperative factors redefined over POD 0–1 (with propofol added to dexmedetomidine) and MME, used doubly robust multinomial IPTW for the average treatment effect (restricted to surgeries from 2016 onward because continued use was almost absent in 2013–2015), fitted a mixed-effects model with a random intercept for the proxy hospital, and moved the landmark to POD 2. Finally, era-specific odds ratios (ORs) (2013–2016, 2017–2019, 2020–2022, and 2023) were estimated with exposure-by-era interaction terms, retaining calendar-year adjustment, and heterogeneity was tested with a cluster-robust Wald test.

Analyses used R version 4.6.1 (R Foundation for Statistical Computing, Vienna, Austria) with the MatchIt, WeightIt, cobalt, lme4, and sandwich packages. A two-sided *P* value <0.05 was considered statistically significant.

## Results

### Study population

Of 662,523 admissions, 251,602 met the cohort eligibility criteria, and 164,549 of these involved patients aged ≥65 years (Figure 1). After exclusion of 11,178 admissions with missing covariates or an unclassifiable procedure, the analytic cohort comprised 153,371 admissions of 142,932 patients at 228 proxy hospitals. Intravenous acetaminophen was given on POD 0 in 97,449 admissions (63.5%), rising from 14.4% in 2014 to 80.3% in 2023; across the 202 proxy hospitals with ≥20 admissions, the median proportion was 66.5% (interquartile range, 49.3–82.0%) (Supplemental Figure S1).

**Figure 1.**
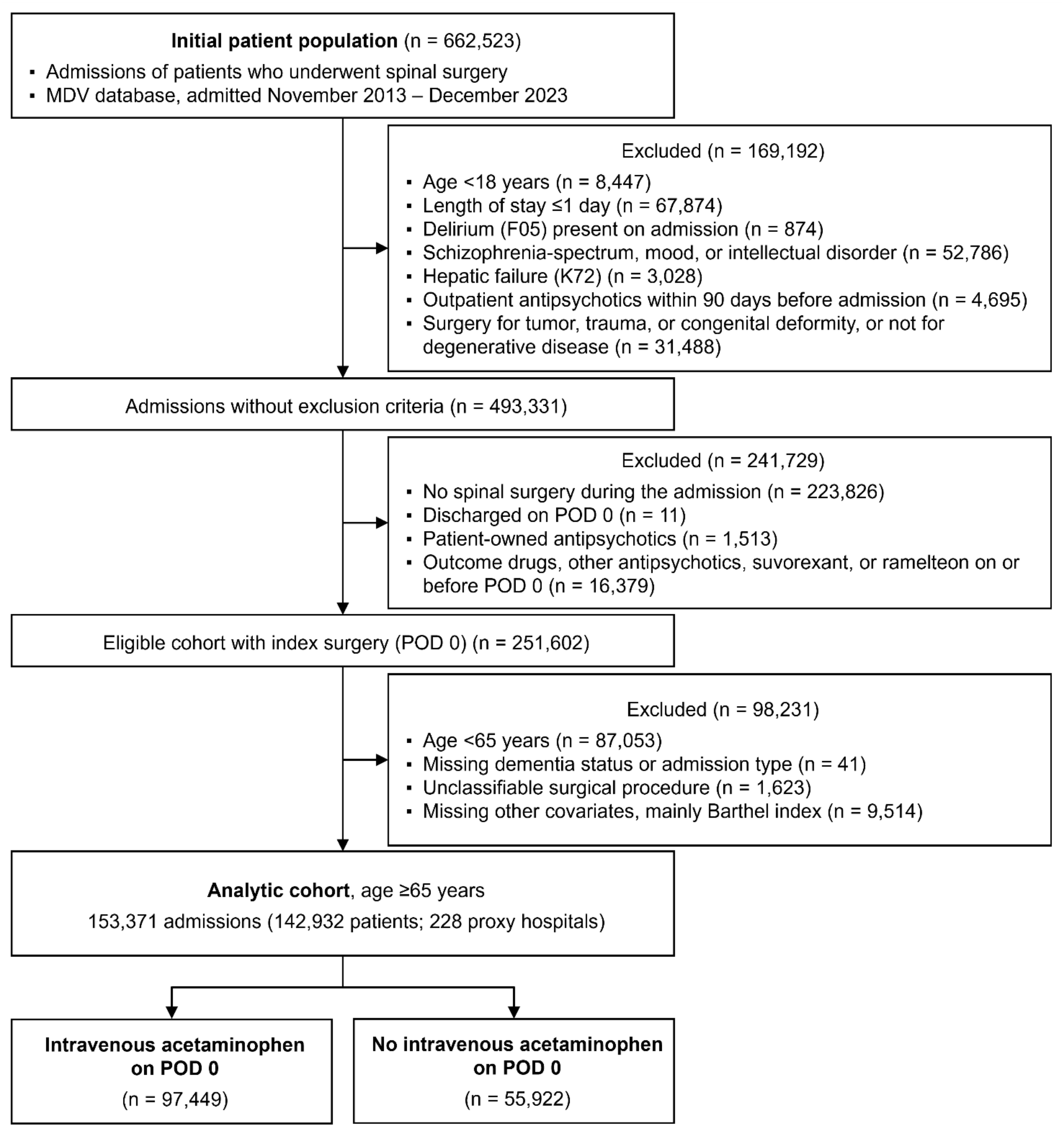
Study flow diagram. Admissions of patients who underwent spinal surgery in the Medical Data Vision database were screened sequentially. Postoperative day (POD) 0 denotes the day of the index spinal surgery. Hospital identifiers were not provided; proxy hospitals were defined from bed size, cancer care hospital designation, and the period of data provision. IV, intravenous.

The mean age was 75.2 ± 6.1 years, and 42.8% of patients were women (Table 1). Open decompression was the most common procedure (55.2%). Patient-level characteristics were similar between the groups, but patients who received intravenous acetaminophen were more often treated at cancer care hospitals (71.4% vs. 56.1%), underwent fusion more often (short-segment, 36.2% vs. 30.9%; long-segment, 4.2% vs. 2.7%), and received NSAIDs on POD 0 less often (44.4% vs. 55.3%). Reflecting the increase in use over time, fewer admissions with than without intravenous acetaminophen involved surgery in 2013–2015 (4.6% vs. 26.7%). Additionally, patients who received intravenous acetaminophen more often stayed in an intensive or high care unit on POD 0 (20.8% vs. 13.9%) and had a longer estimated anesthesia time (median, 210 vs. 180 minutes).

**Table 1.** Baseline characteristics by intravenous acetaminophen on the day of surgery.

| **Characteristic** | **Overall** | **Intravenous acetaminophen** | **No intravenous acetaminophen** | **SMD** |
|---|---|---|---|---|
| Number of admissions | 153,371 | 97,449 | 55,922 |  |
| **Patient characteristics** |  |  |  |  |
| Age, years, mean ± SD | 75.2 ± 6.1 | 75.4 ± 6.1 | 74.8 ± 6.0 | 0.103 |
| Age ≥75 years | 79,920 (52.1%) | 52,210 (53.6%) | 27,710 (49.6%) | 0.081 |
| Female sex | 65,641 (42.8%) | 42,133 (43.2%) | 23,508 (42.0%) | 0.024 |
| Barthel index at admission, median (IQR) | 100 (90–100) | 100 (90–100) | 100 (90–100) | −0.013 |
| Dementia | 10,205 (6.7%) | 6,690 (6.9%) | 3,515 (6.3%) | 0.023 |
| Emergency admission | 10,400 (6.8%) | 6,933 (7.1%) | 3,467 (6.2%) | 0.037 |
| Charlson comorbidity index, mean ± SD | 0.7 ± 1.4 | 0.7 ± 1.4 | 0.7 ± 1.5 | −0.012 |
| Charlson comorbidity index, points |  |  |  |  |
| 0 | 107,255 (69.9%) | 67,899 (69.7%) | 39,356 (70.4%) | −0.015 |
| 1 | 14,354 (9.4%) | 9,444 (9.7%) | 4,910 (8.8%) | 0.031 |
| ≥2 | 31,762 (20.7%) | 20,106 (20.6%) | 11,656 (20.8%) | −0.005 |
| **Surgical characteristics** |  |  |  |  |
| Surgical category |  |  |  |  |
| Minimally invasive | 10,632 (6.9%) | 6,703 (6.9%) | 3,929 (7.0%) | −0.006 |
| Open decompression | 84,711 (55.2%) | 51,466 (52.8%) | 33,245 (59.4%) | −0.134 |
| Short-segment fusion | 52,489 (34.2%) | 35,235 (36.2%) | 17,254 (30.9%) | 0.113 |
| Long-segment fusion | 5,539 (3.6%) | 4,045 (4.2%) | 1,494 (2.7%) | 0.082 |
| Preoperative length of stay, days |  |  |  |  |
| 0 | 1,899 (1.2%) | 1,082 (1.1%) | 817 (1.5%) | −0.031 |
| 1 | 76,839 (50.1%) | 50,209 (51.5%) | 26,630 (47.6%) | 0.078 |
| 2 | 21,553 (14.1%) | 12,554 (12.9%) | 8,999 (16.1%) | −0.091 |
| ≥3 | 53,080 (34.6%) | 33,604 (34.5%) | 19,476 (34.8%) | −0.007 |
| Year of surgery<sup>†</sup> |  |  |  |  |
| 2013–2015 | 19,393 (12.6%) | 4,471 (4.6%) | 14,922 (26.7%) | −0.639 |
| 2016–2017 | 24,500 (16.0%) | 12,803 (13.1%) | 11,697 (20.9%) | −0.208 |
| 2018–2019 | 33,902 (22.1%) | 22,338 (22.9%) | 11,564 (20.7%) | 0.054 |
| 2020–2021 | 36,960 (24.1%) | 27,384 (28.1%) | 9,576 (17.1%) | 0.265 |
| 2022–2023 | 38,616 (25.2%) | 30,453 (31.3%) | 8,163 (14.6%) | 0.404 |
| **Hospital characteristics** |  |  |  |  |
| Hospital bed size |  |  |  |  |
| ≤199 | 15,101 (9.8%) | 7,635 (7.8%) | 7,466 (13.4%) | −0.180 |
| 200–499 | 83,218 (54.3%) | 52,100 (53.5%) | 31,118 (55.6%) | −0.044 |
| ≥500 | 55,052 (35.9%) | 37,714 (38.7%) | 17,338 (31.0%) | 0.162 |
| Cancer care hospital | 100,898 (65.8%) | 69,540 (71.4%) | 31,358 (56.1%) | 0.322 |
| **Analgesics on the day of surgery (POD 0)** |  |  |  |  |
| Non-intravenous acetaminophen | 7,610 (5.0%) | 5,752 (5.9%) | 1,858 (3.3%) | 0.123 |
| Systemic NSAIDs | 74,199 (48.4%) | 43,270 (44.4%) | 30,929 (55.3%) | −0.219 |
| **Perioperative factors<br>(adjusted in sensitivity analyses)** |  |  |  |  |
| Cervical surgery | 31,464 (20.5%) | 19,959 (20.5%) | 11,505 (20.6%) | −0.002 |
| Estimated anesthesia time, minutes, median (IQR)<sup>‡</sup> | 210 (150–270) | 210 (150–270) | 180 (150–270) | 0.074 |
| ICU or HCU on POD 0 | 27,984 (18.2%) | 20,234 (20.8%) | 7,750 (13.9%) | 0.183 |
| Transfusion on POD 0 | 8,920 (5.8%) | 5,449 (5.6%) | 3,471 (6.2%) | −0.026 |
| Dexmedetomidine on POD 0 | 4,429 (2.9%) | 2,994 (3.1%) | 1,435 (2.6%) | 0.031 |
| Preoperative benzodiazepines or hypnotics | 32,677 (21.3%) | 20,405 (20.9%) | 12,272 (21.9%) | −0.025 |
| **Postoperative course<br>(not used for adjustment)** |  |  |  |  |
| Opioids, POD 0–2 | 44,534 (29.0%) | 27,736 (28.5%) | 16,798 (30.0%) | −0.035 |
| Opioid dose among users, POD 0–2, MME, median (IQR) | 30 (15–90) | 30 (15–105) | 30 (15–60) | 0.152 |
| Postoperative length of stay, days, median (IQR) | 15 (11–24) | 15 (11–23) | 16 (12–24) | −0.050 |
| In-hospital death | 527 (0.3%) | 297 (0.3%) | 230 (0.4%) | −0.018 |

IQR, interquartile range; NSAIDs, non-steroidal anti-inflammatory drugs; POD, postoperative day; SD, standard deviation; SMD, standardized mean difference (intravenous acetaminophen minus no intravenous acetaminophen; pooled SD); MME, morphine milligram equivalents; ICU, intensive care unit; HCU, high care unit.
<sup>†</sup> Year of surgery is grouped for presentation; single calendar years were used for adjustment.
<sup>‡</sup> Among admissions with general anesthesia (n = 152,670); estimated from the general anesthesia fee, which increases in 30-minute steps after the first 2 hours.

### Primary outcome

Pharmacologically managed postoperative delirium occurred in 2,541 admissions (1.7%): 1,722 (1.8%) with and 819 (1.5%) without intravenous acetaminophen. Of these events, 47.7% occurred on POD 1 and 71.1% by POD 2. The unadjusted OR was 1.21 (95% confidence interval [CI] 1.00–1.47); after multivariable adjustment, intravenous acetaminophen on POD 0 was not associated with the outcome (adjusted OR 1.00; 95% CI 0.85–1.17; Table 2).

**Table 2.** Association between intravenous acetaminophen on the day of surgery and pharmacologically managed postoperative delirium.

| **Analysis** | **OR (95% CI)** | ***P* value** | **Admissions analyzed** |
|---|---|---|---|
| Unadjusted logistic regression | 1.21 (1.00–1.47) | 0.052 | 153,371 |
| Multivariable logistic regression (primary analysis) | 1.00 (0.85–1.17) | 0.999 | 153,371 |
| Propensity score matching (1:1 with replacement) | 0.95 (0.84–1.08) | 0.460 | 128,679 |
| Inverse probability of treatment weighting (ATT) | 0.96 (0.80–1.16) | 0.701 | 153,371 |

Outcome: pharmacologically managed postoperative delirium, defined as the first new administration of haloperidol injection, quetiapine, or olanzapine on POD 1–7.
Events: intravenous acetaminophen, 1,722/97,449 (1.8%); no intravenous acetaminophen, 819/55,922 (1.5%).
Adjusted for age, sex, Barthel index, dementia, emergency admission, Charlson comorbidity index, surgical category, preoperative length of stay, hospital bed size, cancer care hospital, calendar year, and non-intravenous acetaminophen and NSAIDs on POD 0. Standard errors were clustered on the proxy hospital (patient for propensity score matching).
ATT, average treatment effect in the treated; CI, confidence interval; OR, odds ratio.

Matching paired all 97,449 treated admissions with 31,230 unique controls; the maximum absolute SMD was 0.05 after matching and 0.02 after weighting (Supplemental Figure S2). Matching (OR 0.95; 0.84–1.08) and IPTW (OR 0.96; 0.80–1.16) gave consistent results.

### Sensitivity and subgroup analyses

The null association was robust in all sensitivity analyses (ORs 0.96–1.04), including additional adjustment for opioid use or dose and for perioperative factors (0.96; 0.83–1.10; IPTW 0.90 [0.75–1.08]) (Figure 2; Supplemental Table S3). No association was observed in any surgical subgroup, with ORs ranging from 0.70 (0.38–1.28) for minimally invasive surgery to 1.07 (0.74–1.54) for long-segment fusion, or with alternative outcome definitions: haloperidol injection only, 1.10 (0.93–1.30); the composite including delirium diagnosis codes, 1.15 (0.97–1.37); and the expanded antipsychotic definition, 1.06 (0.93–1.20) (Table 3).

**Figure 2.**
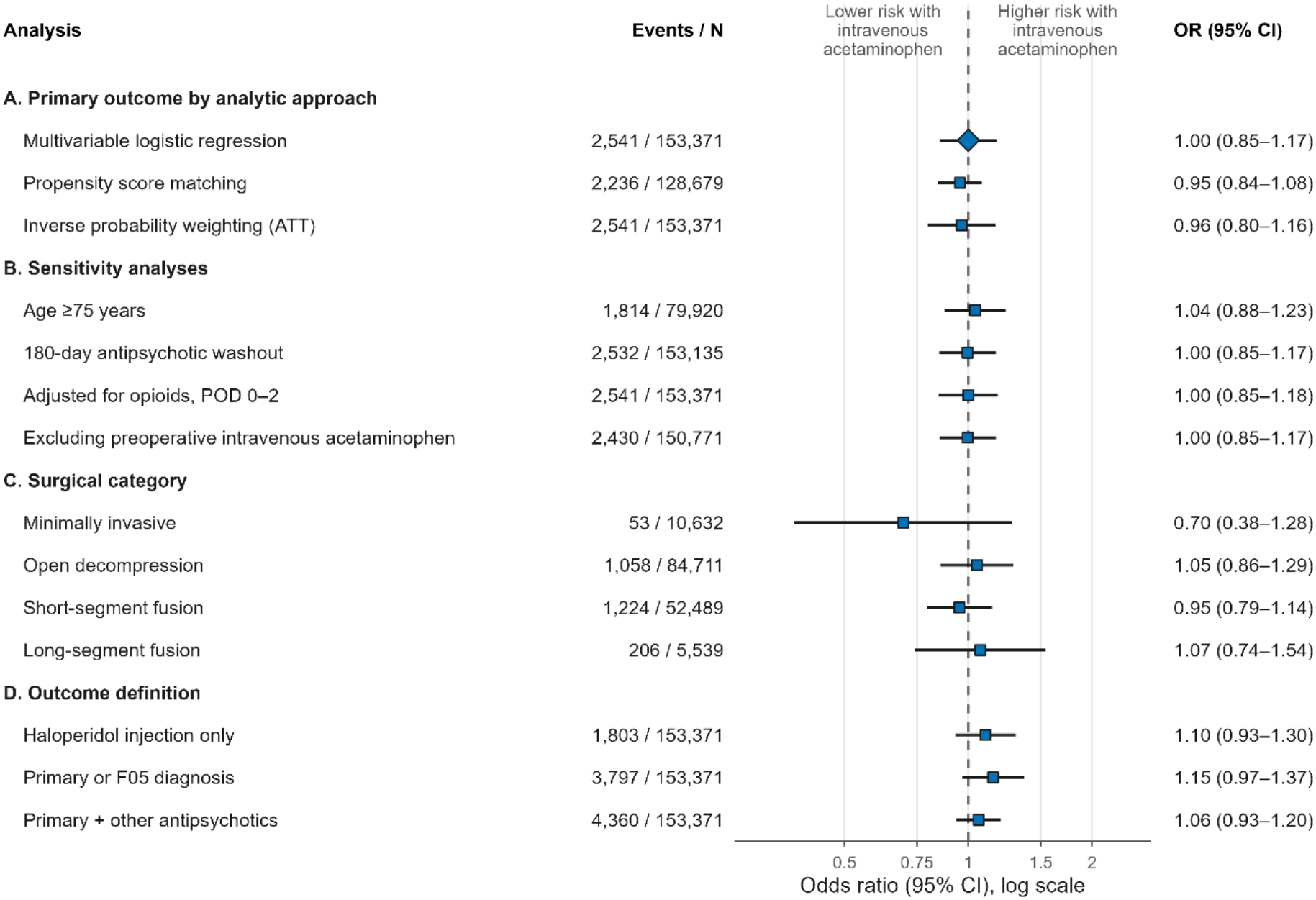
Association between intravenous acetaminophen on the day of surgery and pharmacologically managed postoperative delirium. (A) Primary outcome estimated by multivariable logistic regression (primary analysis, diamond), propensity score matching, and inverse probability of treatment weighting. (B) Selected sensitivity analyses. (C) Subgroups by surgical category. (D) Alternative definitions based on antipsychotics or delirium diagnosis. All models were adjusted for the covariates listed in Table 2. Additional analyses are shown in Supplemental Table S3. The dashed line indicates no association. ATT, average treatment effect in the treated; CI, confidence interval; IV, intravenous; OR, odds ratio; POD, postoperative day.

**Table 3.** Association with alternative outcome definitions.

| **Outcome definition** | **Intravenous acetaminophen** | **No intravenous acetaminophen** | **Adjusted OR (95% CI)** | ***P* value** |
|---|---|---|---|---|
| Primary: haloperidol injection, quetiapine, or olanzapine | 1,722 (1.8%) | 819 (1.5%) | 1.00 (0.85–1.17) | 0.999 |
| Haloperidol injection only | 1,231 (1.3%) | 572 (1.0%) | 1.10 (0.93–1.30) | 0.268 |
| Primary or delirium diagnosis (F05) arising after admission | 2,750 (2.8%) | 1,047 (1.9%) | 1.15 (0.97–1.37) | 0.117 |
| Expanded: primary + risperidone, perospirone, or aripiprazole | 3,037 (3.1%) | 1,323 (2.4%) | 1.06 (0.93–1.20) | 0.367 |

All definitions count first new administrations on POD 1–7, except the diagnosis-based component, which was assessed over the entire admission because onset dates are unavailable.
ORs are adjusted for the covariates listed in Table 2.

A further 1,398 admissions had a primary outcome drug started on POD 0 (1.0% with vs. 0.7% without intravenous acetaminophen), mostly single doses of haloperidol injection (Supplemental Table S3). Counting POD 0 use as onset (154,769 admissions; 3,939 events), the association remained null (OR 1.08; 0.93–1.25). POD 0 use alone was more frequent with intravenous acetaminophen (OR 1.24; 1.00–1.54), and the OR was 1.00 (0.85–1.17) when POD 0 use without continuation was not counted.

### Dose, route, and comparator analyses

In the landmark analysis at POD 2 (151,054 admissions; 735 events on POD 3–7), there was no dose–response relationship: compared with none, the ORs were 0.78 (0.63–0.97) for one administration on POD 0–2, 1.04 (0.76–1.42) for two to three, and 1.15 (0.86–1.54) for four or more. No association was found for acetaminophen by any route on POD 0 (OR 1.02; 0.87–1.19), the average daily dose by any route (ORs 0.86–1.08), intravenous versus non-intravenous acetaminophen only (0.81; 0.53–1.24), intravenous acetaminophen versus NSAIDs alone (1.10; 0.87–1.39), or hospital-level propensity to use intravenous acetaminophen (highest vs. lowest tertile, 1.12; 0.80–1.58).

### Single-day versus continued intravenous acetaminophen

Of the 97,449 POD 0 users, 75.0% received intravenous acetaminophen on POD 0 only; 78.5% of those who continued received fewer than three vials on POD 1. Four vials on POD 1, the daily dose used in DEXACET, were given to 1.9% of POD 0 users. The POD 1 landmark cohort comprised 149,315 admissions, excluding 2,713 admissions in which intravenous acetaminophen was started on POD 1, with 1,282 events on POD 2–7 (Table 4; Figure 3). Crude incidence was 0.79% (417 of 52,763) with no intravenous acetaminophen, 0.80% (581 of 72,426) with POD 0 only, and 1.18% (284 of 24,126) with continued use.

**Table 4.** Single-day versus continued intravenous acetaminophen and pharmacologically managed delirium on POD 2–7 (landmark at POD 1).

| **Group** | **Admissions** | **Events** | **Adjusted OR vs. none (95% CI)** | **Adjusted OR vs. POD 0 only (95% CI)** |
|---|---|---|---|---|
| **Intravenous acetaminophen pattern on POD 0–1** |  |  |  |  |
| None | 52,763 | 417 (0.79%) | Reference | — |
| POD 0 only (single-day use) | 72,426 | 581 (0.80%) | 0.85 (0.69–1.04) | Reference |
| POD 0 and continued on POD 1 | 24,126 | 284 (1.18%) | 1.12 (0.88–1.43) | 1.33 (1.06–1.65) |
| <3 vials on POD 1 | 18,910 | 234 (1.24%) | 1.21 (0.94–1.57) | 1.43 (1.14–1.80) |
| ≥3 vials on POD 1 | 5,216 | 50 (0.96%) | 0.84 (0.61–1.14) | 0.99 (0.71–1.37) |
| **Vials on POD 1 among patients receiving intravenous acetaminophen on POD 0** |  |  |  |  |
| 0 | 72,426 | 581 (0.80%) | — | Reference |
| ≤1 | 12,117 | 147 (1.21%) | — | 1.43 (1.12–1.83) |
| >1 to <3 | 6,793 | 87 (1.28%) | — | 1.49 (1.07–2.08) |
| ≥3 | 5,216 | 50 (0.96%) | — | 0.98 (0.71–1.37) |
| Per additional vial (linear) |  |  | — | 1.07 (0.98–1.18) |

Landmark analysis at POD 1: admissions without the outcome through POD 1 and still hospitalized on POD 1; outcome is the first new administration of haloperidol injection, quetiapine, or olanzapine on POD 2–7. Admissions that started intravenous acetaminophen on POD 1 without POD 0 use are described in the footnote of Supplemental Table S4.
Adjusted for the covariates listed in Table 2, with non-intravenous acetaminophen and NSAIDs redefined over POD 0–1. Standard errors were clustered on the proxy hospital. One vial = 1,000 mg; partial vials reflect weight-based dosing. The same cutoff (3 vials) defines the continued-use subgroups and the vial categories, so the two parts of the table contain the same admissions.
CI, confidence interval; OR, odds ratio; POD, postoperative day.

**Figure 3.**
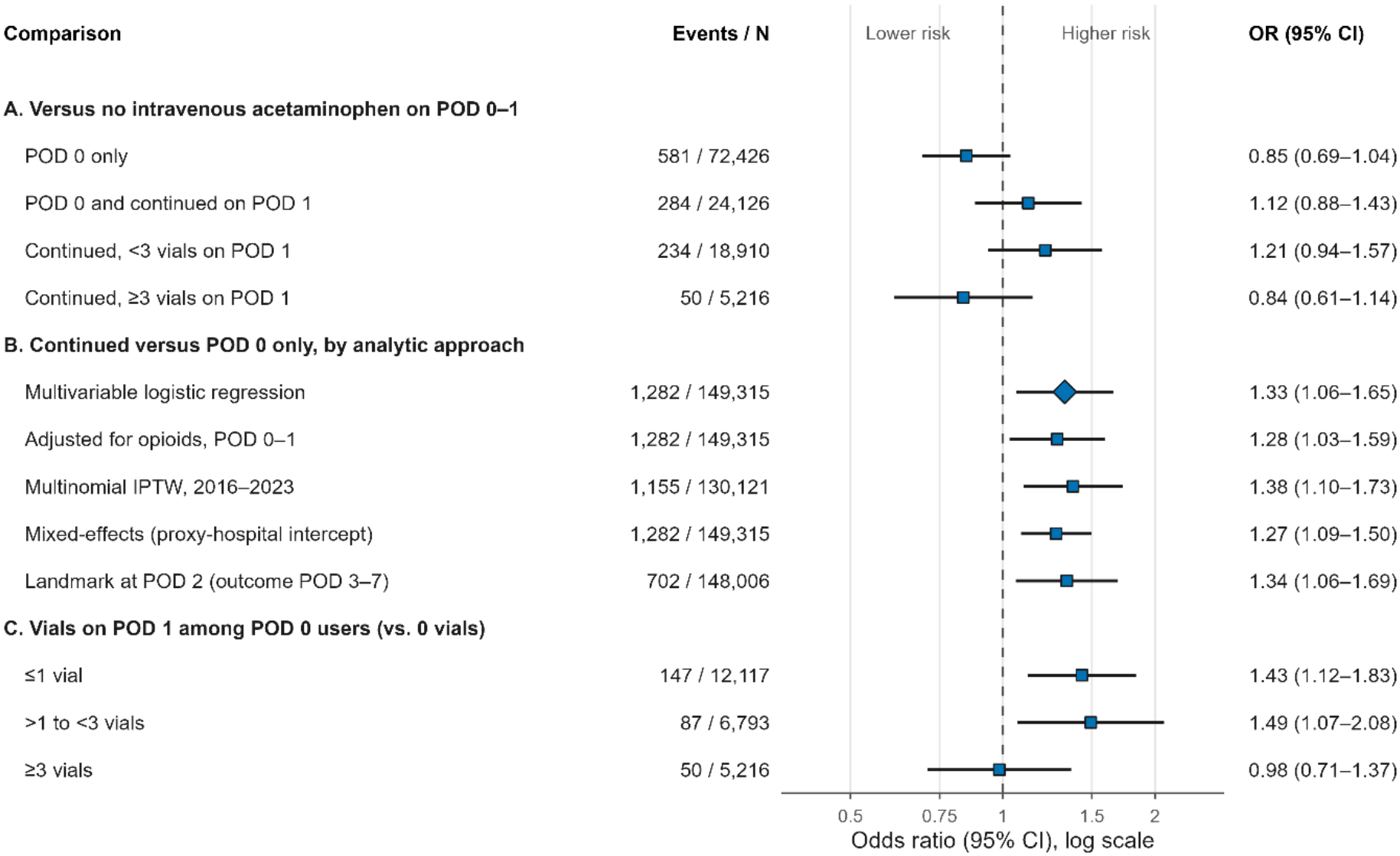
Single-day versus continued intravenous acetaminophen and pharmacologically managed delirium on POD 2–7. Landmark analysis at POD 1 among admissions free of the outcome through POD 1 and hospitalized on POD 1. (A) Patterns of intravenous acetaminophen on POD 0–1 compared with no intravenous acetaminophen; continued use is further divided by the number of vials on POD 1 (<3 or ≥3). (B) Continued use versus POD 0 only by analytic approach: multivariable logistic regression (main analysis, diamond), additional adjustment for opioids on POD 0–1, doubly robust multinomial IPTW restricted to surgeries from 2016 onward, mixed-effects logistic regression with a random intercept for the proxy hospital, and a landmark at POD 2. (C) Number of vials on POD 1 among patients who received intravenous acetaminophen on POD 0, compared with none on POD 1; partial vials reflect weight-based dosing. This landmark analysis was exploratory. Events/N are shown per group in panels A and C and per analysis in panel B. Odds ratios were adjusted for the covariates listed in Table 2, with concurrent analgesics redefined over POD 0–1. CI, confidence interval; IPTW, inverse probability of treatment weighting; OR, odds ratio; POD, postoperative day.

Compared with none, neither single-day use (adjusted OR 0.85; 0.69–1.04) nor continued use (1.12; 0.88–1.43) was significantly associated with the outcome. Compared directly with single-day use, continued use was associated with higher odds (OR 1.33; 1.06–1.65), and this difference was confined to continuation with fewer than three vials on POD 1 (1.43; 1.14–1.80). Continuation with three or more vials (5,216 admissions; 50 events) did not differ from single-day use (0.99; 0.71–1.37) or from no intravenous acetaminophen (0.84; 0.61–1.14), although these estimates were imprecise. By number of vials on POD 1, the ORs were 1.43, 1.49, and 0.98 for ≤1, >1 to <3, and ≥3 vials (Figure 3C), without a monotonic pattern (per vial, 1.07; 0.98–1.18).

The higher odds with continued than with single-day use remained consistent after additional adjustment for opioids on POD 0–1 (OR 1.28; 1.03–1.59), with doubly robust multinomial IPTW in surgeries from 2016 onward (1.38; 1.10–1.73; maximum absolute SMD after weighting, 0.10), in the mixed-effects model (1.27; 1.09–1.50), and with a landmark at POD 2 (1.34; 1.06–1.69) (Figure 3B; Supplemental Table S4). Patients with continued use more often underwent fusion (47.3% vs. 37.8% with single-day use), stayed in an intensive or high care unit on POD 0–1 (25.7% vs. 18.9%), and received opioids on POD 0–1 (34.1% vs. 24.3%; 28.6% with no intravenous acetaminophen). After additional adjustment for perioperative factors and MME on POD 0–1, the association was attenuated (OR 1.20; 0.97–1.48). Single-day use versus none was associated with modestly lower odds with IPTW (0.81; 0.66–0.99), in the mixed-effects model (0.80; 0.69–0.93), and at the POD 2 landmark (0.79; 0.63–0.98), but not in the main analysis or after opioid adjustment (0.85; 0.70–1.05). Admissions that started intravenous acetaminophen on POD 1 had a higher incidence (1.77%; adjusted OR vs. none, 1.58; 1.16–2.15).

### Surgical era

The association did not differ by surgical era (*P* for heterogeneity = 0.57; Supplemental Table S5), with ORs of 1.09 (0.79–1.50) in 2013–2016, 0.98 (0.77–1.26) in 2017–2019, 0.94 (0.77–1.15) in 2020–2022, and 1.14 (0.86–1.51) in 2023.

## Discussion

In this real-world cohort of older adults undergoing elective spine surgery for degenerative disease, intravenous acetaminophen on the day of surgery, as used in routine practice, was not associated with pharmacologically managed postoperative delirium during the first postoperative week. The null association was consistent across analytic approaches, outcome definitions, subgroups, an active comparison with NSAIDs, hospital-level prescribing preference, and surgical eras in which use rose from 14% to 80%. Our findings do not refute the benefit of the scheduled regimen tested in a randomized trial after cardiac surgery;^12^ rather, they indicate that the way intravenous acetaminophen is currently used around spine surgery is not associated with less delirium severe enough to require pharmacological treatment.

The 95% CI of the primary estimate (0.85–1.17) excludes a reduction in odds of more than 15%, and an effect of the size observed in DEXACET (delirium in 10% vs. 28%; OR 0.29)^12^ lies far outside the interval, although smaller effects cannot be ruled out. The outcome occurred in 1.7% of admissions, far below the 40.5% reported when delirium was assessed prospectively after spine surgery^4^ but consistent with the 0.8–1.1% reported for clinically recognized delirium in administrative data from spine surgery.^5,6^ Thus, our outcome captures clinically important delirium requiring antipsychotic treatment, which intravenous acetaminophen, as currently used in Japan, does not appear to prevent.

The difference between trial and routine use is central to interpreting these results. DEXACET enrolled patients undergoing on-pump cardiac surgery, with a high risk of delirium (28% with placebo), daily assessment with the Confusion Assessment Method, and intravenous acetaminophen given every 6 hours for 48 hours within a factorial comparison of postoperative sedatives.^12^ In our cohort, three-quarters of users received intravenous acetaminophen on the day of surgery only, typically as one intraoperative or immediate postoperative dose. Four vials on POD 1, the DEXACET daily dose, were given to fewer than 2% of users.

The proposed mechanism by which acetaminophen may reduce delirium is opioid sparing, possibly with central anti-inflammatory effects; in DEXACET, intravenous acetaminophen reduced breakthrough opioid use,^12^ and opioids are among the medications most consistently associated with delirium.^9^ In our cohort, multimodal analgesia was already common, with 48% of patients receiving NSAIDs on the day of surgery. Opioid use on POD 0–2 was similar with and without intravenous acetaminophen (28.5% vs. 30.0%; median among users, 30 MME in both groups), and adjustment for opioid use or dose did not change the results. In current Japanese practice, therefore, a single dose of intravenous acetaminophen may provide little additional opioid sparing, and the higher cerebrospinal fluid concentrations achieved by the intravenous route^13^ may matter less when the drug is not repeated.

The higher odds with continued than with single-day use should not be read as harm from continuation. Continuation is decided after surgery, and patients with more severe pain, more invasive surgery, or a less favorable early course are more likely to receive additional doses. Consistent with this, patients with continued use more often underwent fusion, stayed in an intensive or high care unit, and received opioids, and adjustment for these factors attenuated the association. The excess was confined to continuation with fewer than three vials and did not increase with dose, opposite to what a protective effect would predict. These features point to confounding by indication and reverse causation rather than a pharmacological effect, as do the higher odds with initiation on POD 1 (OR 1.58). The same selection operates in the opposite direction for single-day use: patients whose intravenous acetaminophen was stopped after the day of surgery are likely to have had an uneventful early course. This may explain the modestly lower odds with single-day use than with no intravenous acetaminophen in some sensitivity analyses and with a single administration in the POD 2 landmark analysis (OR 0.78). Given the null overall association and the inconsistency across analyses, we do not interpret these findings as protective.

In a validation study, antipsychotic use in claims data identified delirium with a sensitivity of 18% and a specificity of 99%, with higher sensitivity for hyperactive and severe delirium.^23^ Our outcome therefore misses many cases, particularly hypoactive delirium, which accounted for nearly half of cases after spine surgery in a prospective study,^4^ but the cases it identifies are likely to be true. With high specificity, nondifferential underascertainment would bias relative estimates only slightly toward the null.

This study has several limitations. First, the outcome definition has low sensitivity, quetiapine is also prescribed for insomnia, and differential misclassification cannot be excluded if hospitals that use intravenous acetaminophen follow distinct delirium protocols. Second, records are dated by day, so intraoperative and postoperative administration on the day of surgery cannot be distinguished, and the order of intravenous acetaminophen and outcome drugs on that day is unknown. Agitation or early delirium on the day of surgery may have prompted intravenous acetaminophen; such patients not given outcome drugs remained in the cohort, which would bias the estimate toward harm and could mask a small benefit. Third, residual confounding is possible. Frailty, preoperative cognitive function, American Society of Anesthesiologists physical status, blood loss, and pain scores were unavailable; anesthesia time was estimated from fees and surgical site from diagnoses; and hospitals were identified only by a proxy that may combine more than one hospital. Fourth, the landmark analyses addressed only later-onset delirium, excluding 47.7% (POD 1 landmark) and 71.1% (POD 2 landmark) of events. Fifth, the exclusion of patients with mood and intellectual disorders (F3x and F7x) may have removed patients at high risk of delirium. Sixth, the participating hospitals may not represent all Japanese hospitals, and the findings may not apply to patients younger than 65 years or to nonelective spine surgery. Finally, the analyses of single-day and continued use were exploratory. Nevertheless, strengths include a large multicenter cohort with patient-level follow-up across facilities, exclusion of prevalent users of outcome drugs with time zero at surgery, landmark analyses for postoperative exposure, and consistent results across analytic approaches.

## Conclusion

In this multicenter cohort of older adults undergoing elective spine surgery, routine intravenous acetaminophen on the day of surgery was not associated with a reduction in pharmacologically managed postoperative delirium. Whether scheduled regimens such as that tested in randomized trials prevent delirium after spine surgery remains to be established.

## Acknowledgments

We would like to thank Ms. Hiromi Mio, Ms. Marie Inagaki, and Ms. Sayoko Mariya for their assistance.

## Ethical approval and informed consent

The study was conducted according to the guidelines of the Declaration of Helsinki and approved by the Institutional Review Board of Nagoya University School of Medicine (No. 2024-0379). The requirement for individual informed consent was waived because the study used only de-identified imaging data.

## Consent to participate

The requirement for individual informed consent was waived because the study used only de-identified data.

## Consent for publication

Not applicable.

## Data availability

The data that support the findings of this study are available from Medical Data Vision Co., Ltd. (MDV) but restrictions apply to the availability of these data, which were used under license for the current study, and so are not publicly available.

## Use of Generative AI

The authors disclose the use of Claude Opus 5.5 (Anthropic) during manuscript preparation. The tool was used to assist with manuscript preparation, including writing analysis code, code refactoring, identifying potential methodological limitations and gaps in the analysis, conducting literature searches, and proofreading the English text. All outputs were carefully evaluated, verified, and edited by the authors. The authors are fully responsible for the accuracy and integrity of the work.

---

**Supplemental Table S1.** Spinal procedure codes, surgical categories, and exclusions.

| **K code** | **Procedure (Japanese)** | **Receipt codes, n** | **Classification** |
|---|---|---|---|
| K116 | Spinal and pelvic bone curettage | 2 | Excluded (tumor, trauma, congenital, or non-degenerative) |
| K117 | Non-incisional reduction of spinal dislocation | 1 | Excluded (tumor, trauma, congenital, or non-degenerative) |
| K117-2 | Non-incisional reduction of cervical spine | 1 | Excluded (tumor, trauma, congenital, or non-degenerative) |
| K118 | Open surgery for spinal and pelvic dislocation | 4 | Excluded (tumor, trauma, congenital, or non-degenerative) |
| K126 | Spinal and pelvic bone (cartilage) tissue harvest | 18 | Not classified (excluded from analysis) |
| K128 | Removal of implants from the spine and pelvis | 2 | Excluded (tumor, trauma, congenital, or non-degenerative) |
| K131 | Laminectomy | 6 | Open decompression |
| K131-2 | Endoscopic laminectomy | 1 | Minimally invasive |
| K132 | Laminoplasty | 6 | Open decompression |
| K133 | Surgery for ossification of the ligamentum flavum | 2 | Open decompression |
| K133-2 | Surgery for ossification of the posterior longitudinal ligament | 1 | Open decompression |
| K134 | Discectomy | 8 | Open decompression |
| K134-2 | Endoscopic discectomy | 2 | Minimally invasive |
| K134-3 | Artificial disc replacement (cervical spine) | 1 | Open decompression |
| K134-4 | Intradiscal enzyme injection therapy | 1 | Excluded (tumor, trauma, congenital, or non-degenerative) |
| K135 | Resection of spinal and pelvic tumors | 2 | Excluded (tumor, trauma, congenital, or non-degenerative) |
| K136 | Surgery for malignant tumors of the spine and pelvis | 2 | Excluded (tumor, trauma, congenital, or non-degenerative) |
| K136-2 | Total en bloc spondylectomy | 1 | Excluded (tumor, trauma, congenital, or non-degenerative) |
| K138 | Spina bifida surgery | 2 | Excluded (tumor, trauma, congenital, or non-degenerative) |
| K139 | Spinal osteotomy | 1 | Excluded (tumor, trauma, congenital, or non-degenerative) |
| K141-3 | Spinal stabiliation surgery | 1 | Fusion (long-segment if a fusion multilevel add-on code is present) |
| K142 1–4 | Anterior fusion, combined anteroposterior fusion, posterolateral fusion, posterior interbody fusion | 8 | Fusion (long-segment if a fusion multilevel add-on code is present) |
| K142 | Multi-segment cases | 8 | Fusion: multilevel add-on (defines long-segment fusion) |
| K142 5 or 6 | Laminectomy or laminoplasty | 5 | Open decompression (laminectomy or laminoplasty) |
| K142-2 | Surgery for spinal scoliosis | 5 | Long-segment fusion |
| K142-3 | Endoscopic spinal fusion (thoracic or lumbar anterior fusion) | 1 | Fusion (long-segment if a fusion multilevel add-on code is present) |
| K142-4 | Percutaneous vertebroplasty | 1 | Excluded (tumor, trauma, congenital, or non-degenerative) |
| K142-5 | Endoscopic laminoplasty | 1 | Minimally invasive |
| K142-6 | Osteosynthesis of odontoid process fractures | 1 | Excluded (tumor, trauma, congenital, or non-degenerative) |
| K142-7 | Lumbar spondylolysis repair | 1 | Not classified (excluded from analysis) |
| K142-8 | Microscopic lumbar spinal canal enlargement and decompression | 1 | Open decompression |
| K143 | Sacroiliac joint fusion | 1 | Excluded (tumor, trauma, congenital, or non-degenerative) |
| K144 | External spinal fusion | 1 | Excluded (tumor, trauma, congenital, or non-degenerative) |
| K191 | Resection of spinal cord tumors | 2 | Excluded (tumor, trauma, congenital, or non-degenerative) |

Procedure names are from the Japanese fee schedule [translate for submission]. Classification was assigned per receipt code; K142 includes both fusion and decompression (laminectomy, laminoplasty) codes. When several codes were recorded in an admission, the most invasive procedure defined the surgical category. Multilevel add-on codes for laminectomy or laminoplasty did not define long-segment fusion.

**Supplemental Table S2.**
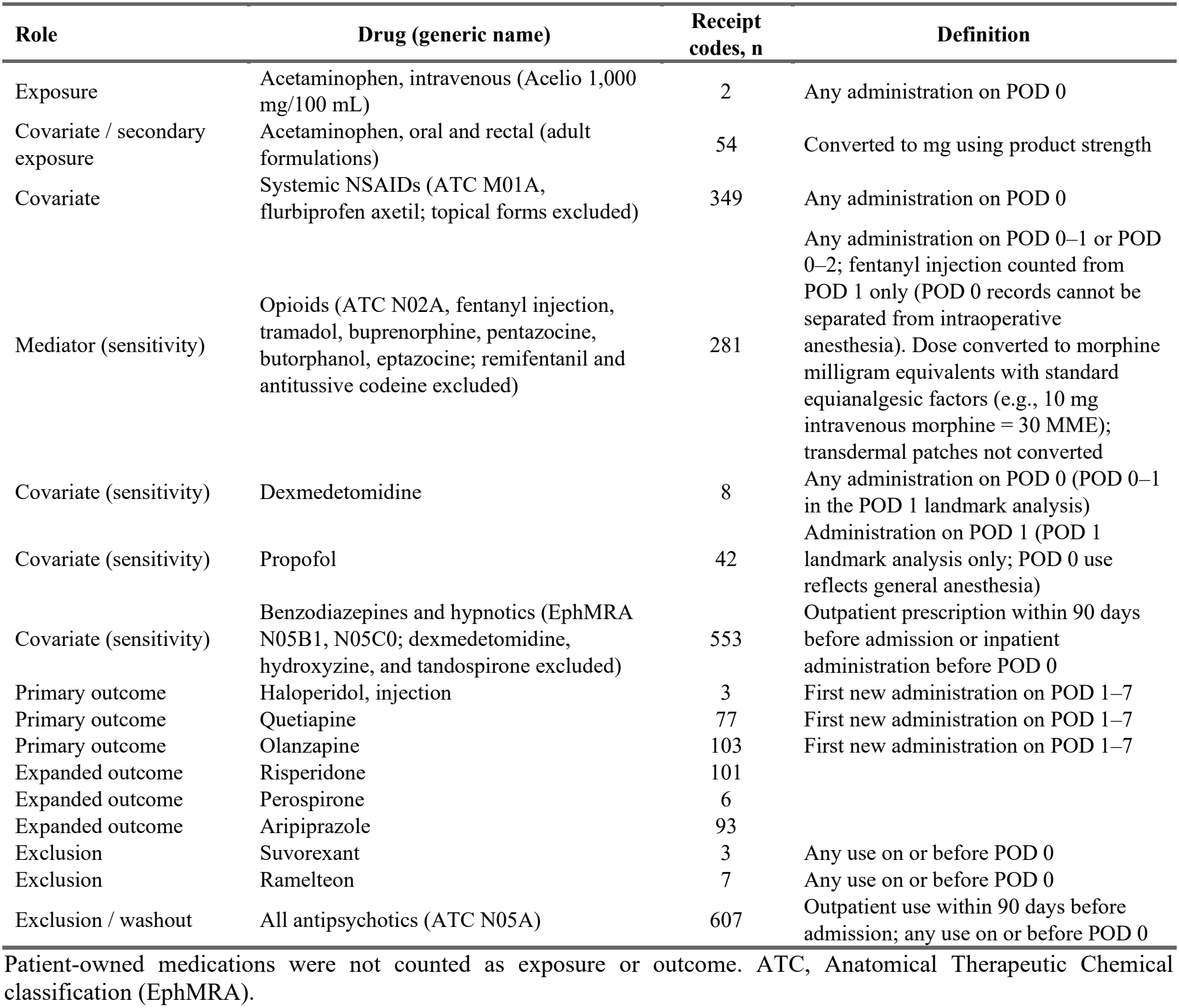
Drugs used to define the exposure, outcomes, and covariates.

| **Role** | **Drug (generic name)** | **Receipt codes, n** | **Definition** |
|---|---|---|---|
| Exposure | Acetaminophen, intravenous (Acelio 1,000 mg/100 mL) | 2 | Any administration on POD 0 |
| Covariate / secondary exposure | Acetaminophen, oral and rectal (adult formulations) | 54 | Converted to mg using product strength |
| Covariate | Systemic NSAIDs (ATC M01A, flurbiprofen axetil; topical forms excluded) | 349 | Any administration on POD 0 |
| Mediator (sensitivity) | Opioids (ATC N02A, fentanyl injection, tramadol, buprenorphine, pentazocine, butorphanol, eptazocine; remifentanil and antitussive codeine excluded) | 281 | Any administration on POD 0–1 or POD 0–2; fentanyl injection counted from POD 1 only (POD 0 records cannot be separated from intraoperative anesthesia). Dose converted to morphine milligram equivalents with standard equianalgesic factors (e.g., 10 mg intravenous morphine = 30 MME); transdermal patches not converted |
| Covariate (sensitivity) | Dexmedetomidine | 8 | Any administration on POD 0 (POD 0–1 in the POD 1 landmark analysis) |
| Covariate (sensitivity) | Propofol | 42 | Administration on POD 1 (POD 1 landmark analysis only; POD 0 use reflects general anesthesia) |
| Covariate (sensitivity) | Benzodiazepines and hypnotics (EphMRA N05B1, N05C0; dexmedetomidine, hydroxyzine, and tandospirone excluded) | 553 | Outpatient prescription within 90 days before admission or inpatient administration before POD 0 |
| Primary outcome | Haloperidol, injection | 3 | First new administration on POD 1–7 |
| Primary outcome | Quetiapine | 77 | First new administration on POD 1–7 |
| Primary outcome | Olanzapine | 103 | First new administration on POD 1–7 |
| Expanded outcome | Risperidone | 101 |  |
| Expanded outcome | Perospirone | 6 |  |
| Expanded outcome | Aripiprazole | 93 |  |
| Exclusion | Suvorexant | 3 | Any use on or before POD 0 |
| Exclusion | Ramelteon | 7 | Any use on or before POD 0 |
| Exclusion / washout | All antipsychotics (ATC N05A) | 607 | Outpatient use within 90 days before admission; any use on or before POD 0 |

Patient-owned medications were not counted as exposure or outcome. ATC, Anatomical Therapeutic Chemical classification (EphMRA).

**Supplemental Table S3.** Sensitivity, subgroup, dose, route, and comparator analyses.

| **Analysis** | **Admissions** | **Events** | **Estimate (95% CI)** | ***P* value** |
|---|---|---|---|---|
| **1. Sensitivity analyses (primary outcome, OR)** |  |  |  |  |
| Patients aged ≥75 years | 79,920 | 1,814 | 1.04 (0.88–1.23) | 0.659 |
| Antipsychotic washout of 180 days | 153,135 | 2,532 | 1.00 (0.85–1.17) | 0.960 |
| Additional adjustment for opioids on POD 0–2 | 153,371 | 2,541 | 1.00 (0.85–1.18) | 0.997 |
| Additional adjustment for opioid dose (MME) on POD 0–2 | 153,371 | 2,541 | 1.00 (0.85–1.17) | 0.958 |
| Additional adjustment for perioperative factors | 153,371 | 2,541 | 0.96 (0.83–1.10) | 0.526 |
| Additional adjustment for perioperative factors, IPTW (ATT) | 153,371 | 2,541 | 0.90 (0.75–1.08) | 0.263 |
| Excluding preoperative intravenous acetaminophen | 150,771 | 2,430 | 1.00 (0.85–1.17) | 0.965 |
| **2. Subgroups by surgical category (OR)** |  |  |  |  |
| Minimally invasive surgery | 10,632 | 53 | 0.70 (0.38–1.28) | 0.244 |
| Open decompression | 84,711 | 1,058 | 1.05 (0.86–1.29) | 0.641 |
| Short-segment fusion | 52,489 | 1,224 | 0.95 (0.79–1.14) | 0.595 |
| Long-segment fusion | 5,539 | 206 | 1.07 (0.74–1.54) | 0.722 |
| **3. Number of intravenous acetaminophen administrations on POD 0–2, landmark analysis of POD 3–7 outcome (OR)** |  |  |  |  |
| 1 administration vs. none | 151,054 | 735 | 0.78 (0.63–0.97) | 0.023 |
| 2–3 administrations vs. none | 151,054 | 735 | 1.04 (0.76–1.42) | 0.801 |
| ≥4 administrations vs. none | 151,054 | 735 | 1.15 (0.86–1.54) | 0.356 |
| **4. Acetaminophen by any route (OR)** |  |  |  |  |
| Acetaminophen by any route on POD 0 vs. none | 153,371 | 2,541 | 1.02 (0.87–1.19) | 0.846 |
| <1,000 mg/day vs. none (average daily dose on POD 0–2, landmark) | 151,054 | 735 | 0.86 (0.69–1.07) | 0.182 |
| 1,000–1,999 mg/day vs. none (average daily dose on POD 0–2, landmark) | 151,054 | 735 | 1.01 (0.73–1.38) | 0.969 |
| ≥2,000 mg/day vs. none (average daily dose on POD 0–2, landmark) | 151,054 | 735 | 1.08 (0.74–1.58) | 0.679 |
| **5. Route of acetaminophen on POD 0 (OR)** |  |  |  |  |
| Non-intravenous only vs. none | 153,371 | 2,541 | 1.22 (0.80–1.87) | 0.357 |
| Intravenous vs. none | 153,371 | 2,541 | 1.01 (0.86–1.19) | 0.900 |
| Intravenous vs. non-intravenous only | 99,307 | 1,768 | 0.81 (0.53–1.24) | 0.336 |
| **6. Active comparator (OR)** |  |  |  |  |
| intravenous acetaminophen alone vs. NSAIDs alone (POD 0) | 80,360 | 1,329 | 1.10 (0.87–1.39) | 0.423 |
| **7. Hospital-level proportion of intravenous acetaminophen use, leave-one-out tertiles (OR)** |  |  |  |  |
| Middle vs. lowest tertile | 153,218 | 2,537 | 1.06 (0.77–1.45) | 0.739 |
| Highest vs. lowest tertile | 153,218 | 2,537 | 1.12 (0.80–1.58) | 0.504 |
| **8. Counting new outcome-drug use on the day of surgery (POD 0) as onset (OR)** |  |  |  |  |
| Onset on POD 0–7 (new outcome-drug use on POD 0 counted as onset) | 154,769 | 3,939 | 1.08 (0.93–1.25) | 0.335 |
| Onset on POD 0–7, also including admissions with other study drugs on POD 0 | 156,695 | 4,012 | 1.08 (0.93–1.26) | 0.305 |
| Onset on POD 0 only | 154,769 | 1,398 | 1.24 (1.00–1.54) | 0.051 |
| Onset on POD 0–7 counted only if continued on POD 1–7 | 154,769 | 2,810 | 1.00 (0.85–1.17) | 0.982 |
| Onset on POD 0–7, excluding single-day POD 0 use | 153,640 | 2,810 | 1.01 (0.86–1.18) | 0.932 |
| Onset on POD 0–7, IPTW (ATT) | 154,769 | 3,939 | 1.05 (0.89–1.24) | 0.568 |

Adjusted for the covariates listed in Table 2 (surgical category omitted in subgroup analyses; concurrent analgesics redefined over POD 0–2 in landmark analyses).
Perioperative factors: ICU or HCU stay, transfusion, and dexmedetomidine on POD 0; preoperative benzodiazepines or hypnotics; estimated anesthesia time (≤3, >3–4, >4–5, or >5 hours, or no general anesthesia); and surgical site (cervical, thoracolumbar, or unknown). MME, morphine milligram equivalents (none or tertiles among users).
Section 8 adds admissions with new use of the primary outcome drugs on POD 0 (excluded from the primary analysis as prevalent use) and counts POD 0 use as onset. Of these POD 0 users, 93% received haloperidol injection alone, and about 80% received no outcome drug on POD 1–7.

**Supplemental Table S4.** Sensitivity analyses for intravenous acetaminophen patterns on POD 0–1.

| **Analysis** | **Admissions** | **Events** | **POD 0 only vs. none** | **Continued vs. none** | **Continued vs. POD 0 only** |
|---|---|---|---|---|---|
| Multivariable logistic regression (main) | 149,315 | 1,282 | 0.85 (0.69–1.04) | 1.12 (0.88–1.43) | 1.33 (1.06–1.65) |
| Additional adjustment for opioids on POD 0–1 | 149,315 | 1,282 | 0.85 (0.70–1.05) | 1.09 (0.86–1.40) | 1.28 (1.03–1.59) |
| Additional adjustment for perioperative factors and opioid dose (MME) on POD 0–1 | 149,315 | 1,282 | 0.86 (0.72–1.03) | 1.03 (0.82–1.29) | 1.20 (0.97–1.48) |
| Multinomial IPTW (ATE), doubly robust, surgery 2016–2023 | 130,121 | 1,155 | 0.81 (0.66–0.99) | 1.11 (0.86–1.44) | 1.38 (1.10–1.73) |
| Mixed-effects logistic regression (proxy-hospital random intercept) | 149,315 | 1,282 | 0.80 (0.69–0.93) | 1.02 (0.85–1.23) | 1.27 (1.09–1.50) |
| Landmark at POD 2 (pattern on POD 0–2, outcome on POD 3–7) | 148,006 | 702 | 0.79 (0.63–0.98) | 1.05 (0.80–1.39) | 1.34 (1.06–1.69) |

Values are adjusted ORs (95% CI). Continued, intravenous acetaminophen on POD 0 and POD 1 (POD 0 and POD 1–2 in the POD 2 landmark analysis). Estimates follow the design of Table 4 unless stated.
Admissions that started intravenous acetaminophen on POD 1 without POD 0 use (n = 2,713; 48 events, 1.77%) were excluded from the comparisons; their adjusted OR versus none was 1.58 (1.16–2.15).
Perioperative factors in the POD 1 landmark analysis: ICU or HCU stay, transfusion, and sedation (dexmedetomidine on POD 0–1 or propofol on POD 1) over POD 0–1; preoperative benzodiazepines or hypnotics; estimated anesthesia time; and surgical site. Opioid dose on POD 0–1 in morphine milligram equivalents (MME; none or tertiles among users).
IPTW was restricted to surgery in 2016 or later because continued use was almost absent in 2013–2015 (positivity); weights were trimmed at the 99th percentile and covariates were included in the weighted outcome model. Maximum absolute SMD after weighting was ≤0.10 for all pairwise contrasts. The mixed-effects model included a random intercept for the proxy hospital instead of cluster-robust standard errors.
ATE, average treatment effect; IPTW, inverse probability of treatment weighting; SMD, standardized mean difference.

**Supplemental Table S5.** Association between intravenous acetaminophen on the day of surgery and delirium by surgical era.

| **Year of surgery** | **intravenous acetaminophen, events/N** | **No intravenous acetaminophen, events/N** | **Adjusted OR (95% CI)** |
|---|---|---|---|
| 2013–2016 | 143/9,546 (1.5%) | 248/20,639 (1.2%) | 1.09 (0.79–1.50) |
| 2017–2019 | 509/30,066 (1.7%) | 274/17,544 (1.6%) | 0.98 (0.77–1.26) |
| 2020–2022 | 760/42,194 (1.8%) | 236/13,910 (1.7%) | 0.94 (0.77–1.15) |
| 2023 | 310/15,643 (2.0%) | 61/3,829 (1.6%) | 1.14 (0.86–1.51) |

Primary design (intravenous acetaminophen on POD 0; outcome on POD 1–7). Era-specific ORs were estimated with interaction terms between intravenous acetaminophen and surgical era, retaining single calendar-year adjustment and all covariates listed in Table 2.
*P* for heterogeneity across eras = 0.57 (Wald test with cluster-robust variance).

**Supplemental Figure S1.**
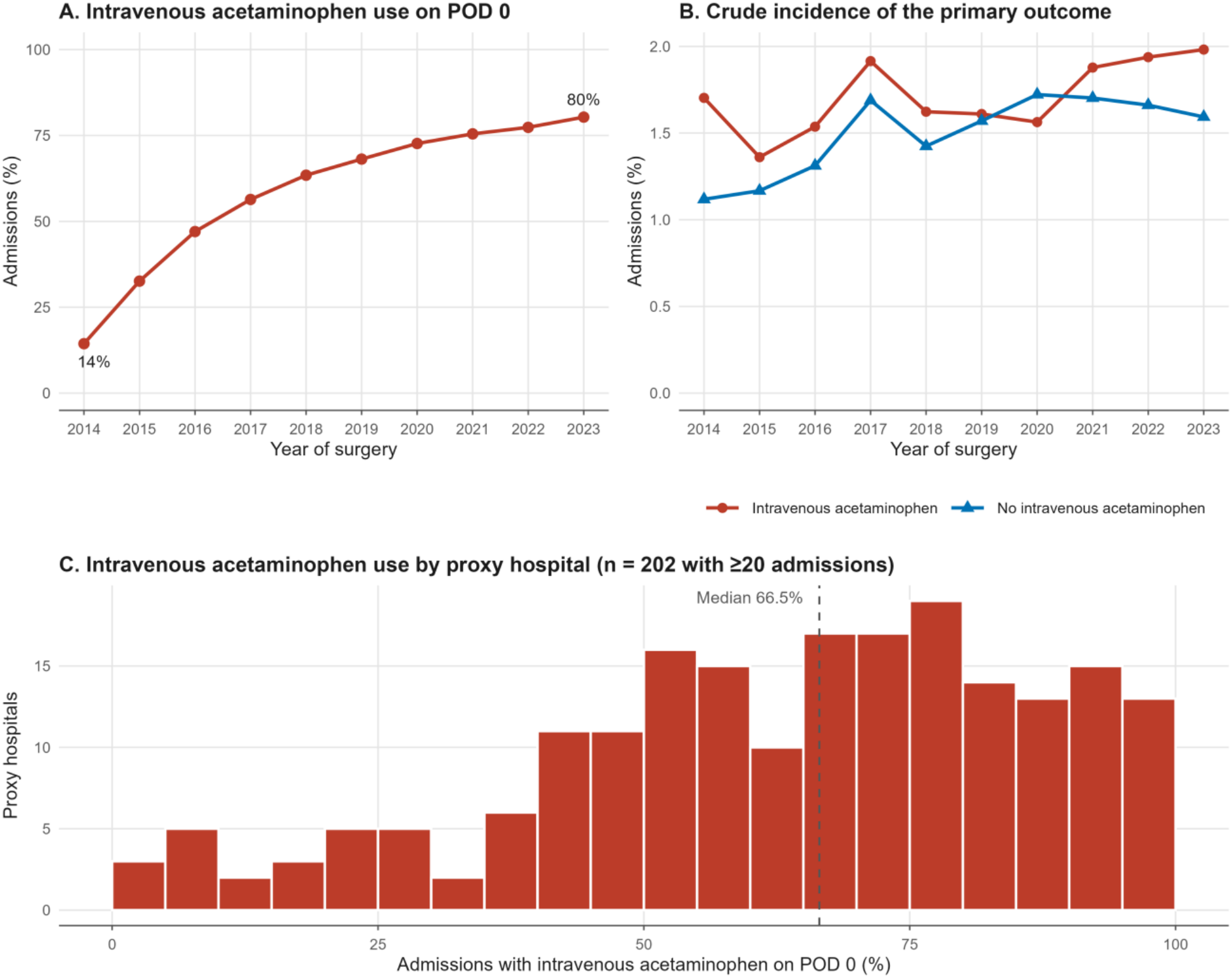
Use of intravenous acetaminophen and incidence of the primary outcome. (A) Proportion of admissions with intravenous acetaminophen on POD 0 by year of surgery. (B) Crude incidence of pharmacologically managed postoperative delirium by year and exposure group. (C) Distribution of the proportion of admissions with intravenous acetaminophen on POD 0 across 202 proxy hospitals with ≥20 eligible admissions; the dashed line indicates the median. Surgeries in November–December 2013 are omitted from panels A and B.

**Supplemental Figure S2.**
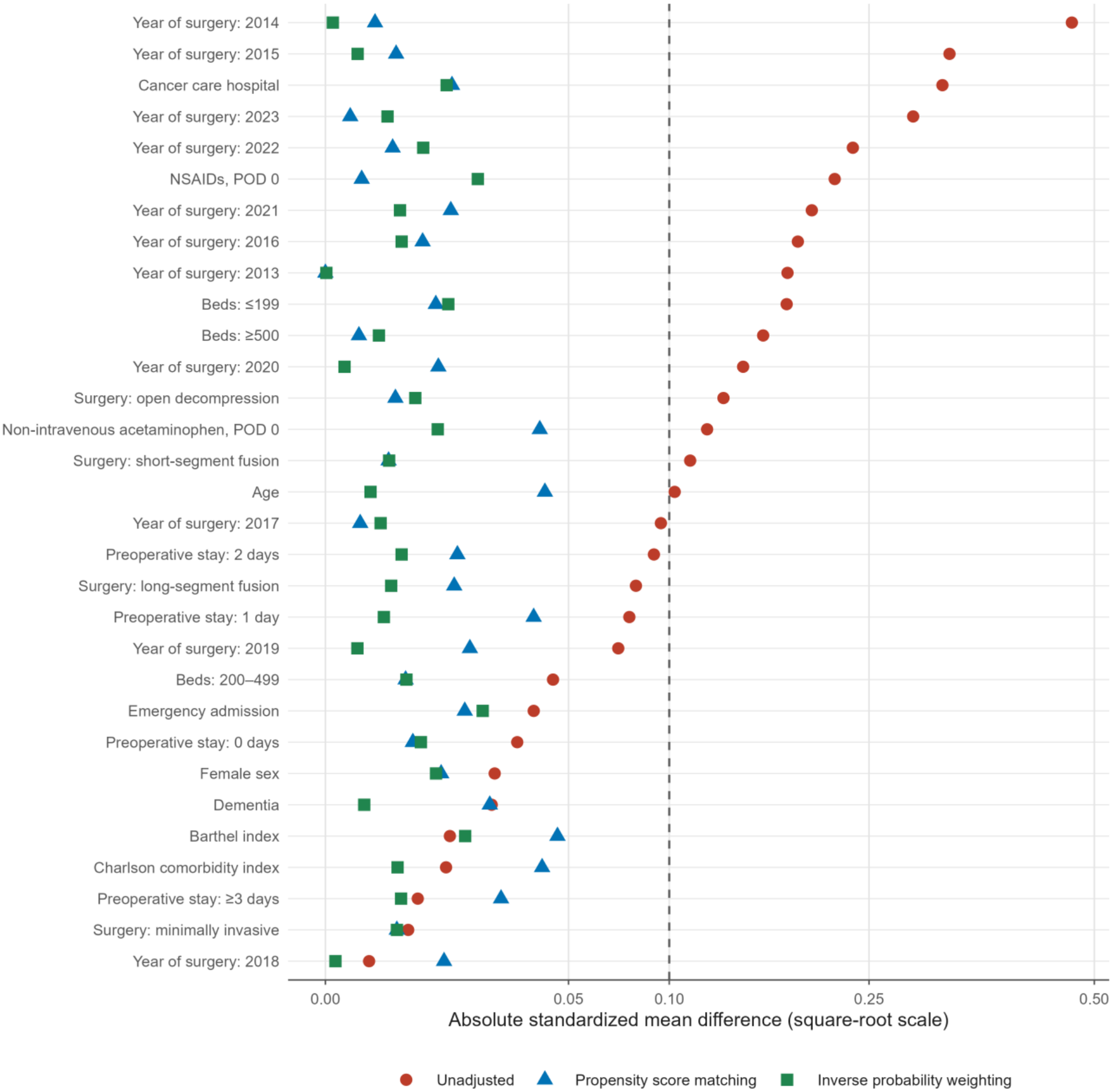
Covariate balance before and after adjustment. Absolute standardized mean differences between admissions with and without intravenous acetaminophen on POD 0, before adjustment, after 1:1 propensity score matching with replacement, and after inverse probability of treatment weighting (average treatment effect in the treated). Standardized mean differences are computed with the pooled standard deviation, as in Table 1. The dashed line indicates 0.1.

